# Explainable machine learning to predict delayed detection of infectious disease outbreaks in Uganda: A retrospective analysis of the national public health emergency compendium, 2000–2020

**DOI:** 10.64898/2026.12.22.26371298

**Authors:** Charles Kiwalabye

**Affiliations:** Department of Computing, Faculty of Science and Technology, Victoria University, Kampala, Uganda

## Abstract

Detecting an outbreak quickly is the first step in limiting its impact, and the 7-1-7 target asks that every outbreak be detected within 7 days of emergence. I assessed whether information available when an outbreak begins can identify outbreaks likely to miss this target, using explainable machine learning. I analysed Uganda’s national public health emergency compendium (835 outbreak records, 2000–2020), including infectious disease outbreaks with a recorded interval from outbreak start to detection and excluding COVID-19 and malaria. The outcome was detection more than 7 days after outbreak start, and the predictors were disease group, region, year and month of onset, and the district’s recent outbreak history. Penalised logistic regression, random forest and gradient boosting (XGBoost) models were compared with a model based on disease group alone, using repeated cross-validation and temporal validation on outbreaks from 2019–2020, and Shapley additive explanations were used to interpret the random forest. Of 438 outbreaks in 127 districts, 55 (12.6%) were detected more than 7 days after onset. Delayed detection occurred in 50.0% of viral haemorrhagic fever outbreaks, compared with 9.7% of measles and 9.5% of rubella outbreaks. The cross-validated area under the receiver operating characteristic curve was 0.55 for disease group alone, 0.58 for penalised logistic regression, 0.63 for the random forest and 0.65 for XGBoost. In temporal validation, no model discriminated better than chance (area 0.41–0.53). The explanations showed that the second most influential predictor, year of onset, reflected 11 outbreaks recorded before 2015, all viral haemorrhagic fevers, of which 8 were detected late. Beyond the high risk for viral haemorrhagic fevers, characteristics known at outbreak onset carried little information about which outbreaks would be detected late. Predicting detection delay is likely to require data on surveillance processes, such as reporting completeness and laboratory access, rather than more complex algorithms.

**Author summary:** When an infectious disease outbreak begins, every day it goes unnoticed gives it time to grow. Global health experts have proposed that every outbreak should be detected within 7 days of starting. I wanted to know whether it is possible to predict, at the start of an outbreak, which outbreaks are likely to miss this target, so that surveillance teams could give them extra attention. I used Uganda’s national record of more than 800 outbreaks between 2000 and 2020 and tested several machine learning methods, together with a technique that shows how each model reaches its predictions. About one in eight outbreaks was detected late, and half of the outbreaks of viral haemorrhagic fevers, such as Ebola and Marburg, were. Apart from the type of disease, however, the information available at the start of an outbreak said little about whether it would be detected late. The models looked promising at first, but the explanations showed that they had partly learnt how older outbreaks were recorded, and they failed when tested on later years. My findings suggest that better predictions will need information on how surveillance systems actually work, such as reporting completeness and laboratory access, rather than more complex algorithms.

## Introduction

Infectious disease outbreaks remain the most frequent public health emergencies in Uganda, as in much of sub-Saharan Africa [1]. The country has invested heavily in the systems that detect and respond to them, including a national public health institute, a field epidemiology fellowship, a public health emergency operations centre and electronic Integrated Disease Surveillance and Response (eIDSR) reporting on the District Health Information Software 2 (DHIS2) platform [1]. How much these investments limit the harm of an outbreak depends to a large extent on how quickly an emerging outbreak is recognised.

The 7-1-7 target was proposed to make that speed measurable. It asks that every suspected outbreak be detected within 7 days of emergence, that public health authorities be notified within 1 day of detection, and that early response actions be completed within 7 days of notification [2]. Applied retrospectively, timeliness metrics show wide variation in performance. Across 296 outbreaks reported to the World Health Organization (WHO) African Region in 2017–2019, the time to detection shortened over the period but remained long for many events [3]. In a five-country implementation study that included Uganda, 22 of 41 public health events (54%) met the 7-day detection target, compared with 71% for the notification target [4]. Detection is therefore often the slowest link.

Uganda has adopted the 7-1-7 target and applies it to individual outbreaks [5], and a growing body of Ugandan work has examined outbreak timeliness. Fieldhouse and colleagues showed that most outbreak milestones can feasibly be tracked across sectors [6], and in 81 multisectoral outbreaks from 2018–2022 found a median of 3 days from outbreak start to detection, with viral haemorrhagic fever (VHF) outbreaks detected more slowly than others [7]. A retrospective review of 84 outbreaks from 2017–2022 found that longer detection times were associated with more cases, more deaths and longer outbreaks [8]. Together, these studies establish that detection delay matters for outcomes in Uganda and that it varies by type of outbreak.

These studies share features that leave an important question open. They used Cox or other regression models to estimate associations rather than to predict which outbreaks will be detected late; they analysed about 80 events over five or six years; and they did not assess how well any set of characteristics can identify, in advance, outbreaks at high risk of delayed detection. Such a prediction is what would allow surveillance resources, such as active case finding or laboratory support, to be directed to the diseases, places and times where detection is most likely to fail.

Machine learning methods such as random forests and gradient boosting can model non-linear relationships and interactions between predictors [9, 10], but their advantage over well-specified logistic regression is often small [11], and their predictions are difficult to interpret. Shapley additive explanations (SHAP) address the second problem by attributing each prediction to the contributing predictors in a consistent way [12]. A model that is both validated and explainable is more likely to be trusted by public health decision-makers, and explanations can also reveal when a model has learnt artefacts of how the data were collected. Uganda’s national public health emergency compendium, which documents more than 800 outbreaks since 2000 with dated detection milestones [1], provides a larger and longer record than has so far been used to study detection timeliness.

A model of this kind is intended as decision support: by flagging, when an outbreak begins, those at high risk of late detection, it could help surveillance officers direct active case finding, laboratory support and supervision to where they are most needed. This study aimed to develop and internally validate explainable machine learning models to predict failure to meet the 7-day detection target among infectious disease outbreaks recorded in Uganda’s national public health emergency compendium. The specific objectives were: (1) to describe the timeliness of outbreak detection by disease, region and year; (2) to compare the predictive performance of machine learning models with penalised logistic regression and with a model based on disease group alone; and (3) to identify, using SHAP, the outbreak characteristics that contribute most to predicted detection delay.

## Materials and methods

### Study design and reporting

We conducted a retrospective analysis of routinely documented outbreak records to develop and internally validate prediction models for delayed outbreak detection. The study is reported in accordance with the TRIPOD+AI statement for prediction model studies that use regression or machine learning methods [13]; the completed checklist is provided in S1 Checklist.

### Setting and data source

Data were obtained from Uganda’s electronic compendium of public health emergencies, established by the Uganda National Institute of Public Health with partners on the eIDSR module of DHIS2 [1]. The compendium combines retrospective records of public health emergencies since 2000, compiled from published literature and outbreak investigation and situation reports, with prospective entries for new events. For each event it records the disease, the affected region and district, and the dates of key milestones, including the outbreak start date (symptom onset of the index case or, where unknown, the first contact with the health system) and the detection date (the earliest contact of the outbreak with the health system) [1]. We used the publicly released version of the dataset (Outbreak Timeliness Metrics Dataset.xlsx, Figshare, https://doi.org/10.6084/m9.figshare.21792668.v1). The analysis used the cleaned worksheet covering 2000–2020, which contains 835 disease outbreak records and 37 variables. The other worksheets contain frequency summaries and disease-specific extracts of the same records and were not used.

### Eligibility criteria

We included infectious disease outbreaks with a recorded start-to-detection interval. We excluded COVID-19 and malaria records because their start and detection dates were recorded as the same day in almost all cases, which reflects how these events were documented (mass testing for COVID-19 and threshold-based upsurge reporting for malaria) rather than the time from emergence to detection. We also excluded non-infectious events (poisonings and podoconiosis) and records with implausible intervals (negative or more than 365 days), which indicated data-entry errors. We checked for exact duplicate records.

### Outcome

The primary outcome was delayed detection, defined as failure to meet the 7-1-7 detection target: an interval of more than 7 days from outbreak start to detection [2, 4]. We used the interval variable supplied in the dataset, which agreed exactly with the interval calculated from the recorded dates in all records where both were available. The notification and response targets could not be assessed, because the dataset does not record the date of notification to public health authorities and response dates were available for few events.

### Candidate predictors

Candidate predictors were restricted to characteristics that would be known, or could reasonably be anticipated, when an outbreak begins, so that the model could in principle be used prospectively. They were: disease group (measles, rubella, VHF [Ebola, Marburg, Crimean–Congo haemorrhagic fever, Rift Valley fever and yellow fever] and other diseases); administrative region (Central, Eastern, Northern, Western); calendar year of onset; month of onset, encoded as sine and cosine terms to represent seasonality; and the district’s outbreak history, defined as the number of outbreaks of any disease recorded in the compendium in the same district during the preceding 12 months. Outbreak history was calculated using only records with earlier start dates, so that no information from the future entered any prediction. Case counts and deaths were not used because they are known only after detection. Region labels were harmonised for spelling and capitalisation, and the 4 records with missing region were assigned the region of their district. Month of onset was taken from the start date or, where this was missing, derived from the detection date and the interval; it remained missing for 2 records, which were assigned the most common month. District outbreak history could not be calculated for 2 records without dates and was set to zero. Together these ten predictor parameters formed the full model.

### Sample size

We assessed the adequacy of the sample using the approach of Riley and colleagues for binary outcomes [14]. With 438 outbreaks, an outcome prevalence of 0.126, 10 candidate parameters and an anticipated Cox–Snell R² of 0.08 (15% of the maximum possible value of 0.53), about 1,081 outbreaks with 136 events would be needed to limit expected overfitting to a shrinkage factor of 0.9. Because the available sample was smaller, we used penalised estimation and regularisation, evaluated performance by repeated cross-validation rather than a single split, and interpret the results as exploratory.

### Model development

We developed four models. The reference model was logistic regression with L2 (ridge) penalisation. We compared it with a random forest [9] and extreme gradient boosting (XGBoost) [10] and, as a minimal benchmark, an unpenalised logistic regression containing disease group alone, which represents what could be predicted from the type of outbreak only. Hyperparameters were tuned within each training set by 3-fold cross-validation, optimising the area under the precision–recall curve (AUPRC); the search grids are given in S1 File. We did not apply resampling or class weights for the class imbalance, because such corrections distort predicted probabilities [15].

### Model validation and performance

All eligible records were used for development, and performance was estimated by internal validation with 20 repeats of stratified 5-fold cross-validation, with tuning nested inside each training fold [14]. Out-of-fold predictions from each repeat were pooled to calculate performance for that repeat; we report the median across repeats with the 2.5th and 97.5th percentiles, which describe variability due to data partitioning and do not fully capture sampling uncertainty. As a stricter test, we performed temporal validation by training the models on outbreaks that began up to the end of 2018 and testing them on outbreaks that began in 2019–2020, with 95% confidence intervals from 2,000 bootstrap samples of the test set. Discrimination was measured with the area under the receiver operating characteristic curve (AUROC) and the AUPRC, the latter interpreted against the outcome prevalence. Calibration was assessed with calibration plots, the calibration intercept and slope, and the Brier score [16]. To describe performance at a practical operating point, we report sensitivity, specificity and positive predictive value (PPV) when the 20% of outbreaks with the highest predicted risk are flagged. Differences in AUROC and AUPRC between each model and the reference model were calculated within each repeat.

### Explainability analysis

We used SHAP to explain the machine learning model with the highest cross-validated AUPRC, the pre-specified tuning criterion [12], using TreeSHAP [17] on the model refitted to all data. SHAP values were expressed on the probability scale. Global importance was summarised as the mean absolute SHAP value of each predictor, with the dummy or trigonometric terms of disease group, region and month summed into one value per predictor. Direction and shape of effects were displayed with summary and dependence plots, and a local explanation was produced for the delayed outbreak with the highest predicted risk. To assess stability, we refitted the model in 20 training folds (4 repeats of 5-fold cross-validation), computed importance in the corresponding test folds and summarised agreement between importance rankings with Spearman rank correlation. We also compared the SHAP results with the coefficients of the penalised logistic regression. SHAP values describe how the model uses each predictor and were interpreted as associations, not causal effects.

### Sensitivity analyses

We repeated the comparison of penalised logistic regression and the random forest (5 repeats of 5-fold cross-validation) (1) excluding outbreaks with an interval of 0 days, because the start date may default to the first health-system contact when symptom onset is unknown, making the two dates identical by definition; (2) restricting the data to outbreaks that began in 2015– 2020, when prospective eIDSR reporting was in place; and (3) using a 14-day threshold to define delayed detection. In (4), we modelled the interval as a continuous outcome (log-transformed days) using ridge regression and an XGBoost regressor.

### Fairness, clustering and registration

The unit of analysis was the outbreak rather than the individual, and the compendium contains no sociodemographic information about affected populations, so fairness across sociodemographic groups could not be assessed. Outbreaks were clustered within districts and regions; because of the small number of events, we did not estimate model performance separately for each region, and instead included region as a predictor. No study protocol was registered or published in advance.

### Patient and public involvement

Patients and members of the public were not involved in the design, conduct or reporting of this study, which used aggregated outbreak-level data.

### Software

Analyses were performed in Python 3.13 with pandas, scikit-learn 1.9 [18], XGBoost 3.4, SHAP 0.54 and statsmodels. The analysis code is available on GitHub (https://github.com/petrellicharz45/outbreak-timeliness-ml-uganda) and archived on Zenodo (https://doi.org/10.5281/zenodo.25481295).

### Ethics statement

This study was a secondary analysis of publicly available, aggregated outbreak-level data that contain no individual-level or identifiable information about people. Ethics approval and consent to participate were therefore not required.

## Results

### Study population and timeliness of detection

Of the 835 records in the compendium, 397 were excluded: 135 COVID-19 outbreaks, 182 malaria outbreaks, 7 non-infectious events, 71 outbreaks without a recorded start-to-detection interval and 2 with implausible intervals; no exact duplicates were found (Fig 1). The 438 analysed outbreaks occurred in 127 districts, and 427 (97.5%) began in 2015–2020. Measles (206) and rubella (189) accounted for 90.2% of outbreaks; there were 26 VHF outbreaks and 17 outbreaks of other diseases, mainly cholera and anthrax (Table 1).

**Fig 1.**
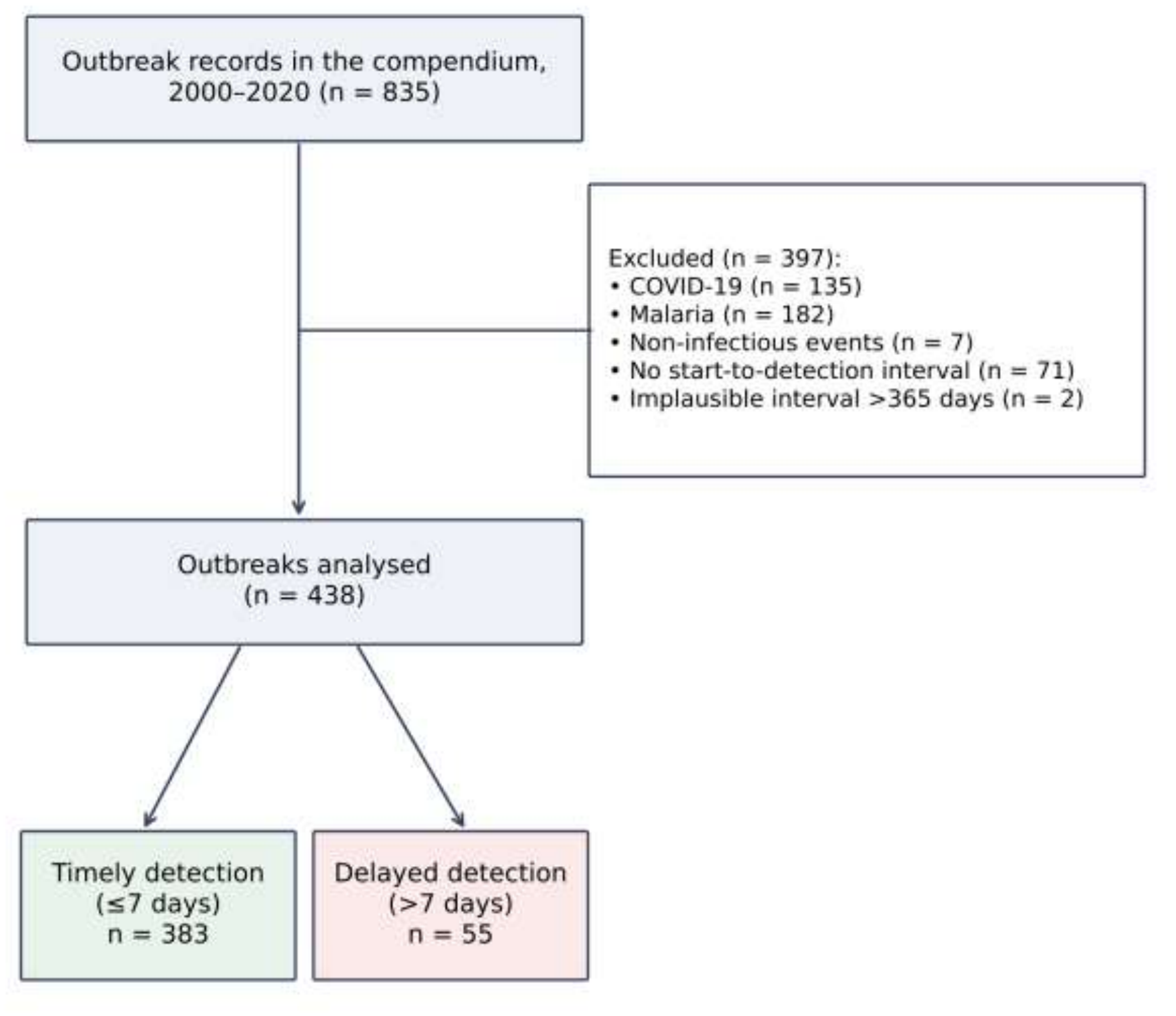
Flow of outbreak records included in the analysis, Uganda 2000–2020. The median interval from outbreak start to detection was 2 days (interquartile range [IQR] 1– 5); 85 outbreaks (19.4%) had an interval of 0 days and the longest was 96 days. In total, 55 outbreaks (12.6%) were detected more than 7 days after onset and 21 (4.8%) more than 14 days after onset. Delayed detection was much more common for VHFs (13 of 26, 50.0%; median interval 7 days) than for measles (20 of 206, 9.7%) or rubella (18 of 189, 9.5%), both with a median of 2 days (Fig 2a). The proportion delayed also varied by period: all 11 outbreaks recorded before 2015 were VHFs, and 8 of them were detected late, whereas among outbreaks from 2015 onwards the annual proportion ranged from 4.9% in 2016 to 20.3% in 2017 (Fig 2b). The proportion did not differ significantly by region, and district outbreak history was similar in timely and delayed outbreaks (Table 1).

**Fig 2.**
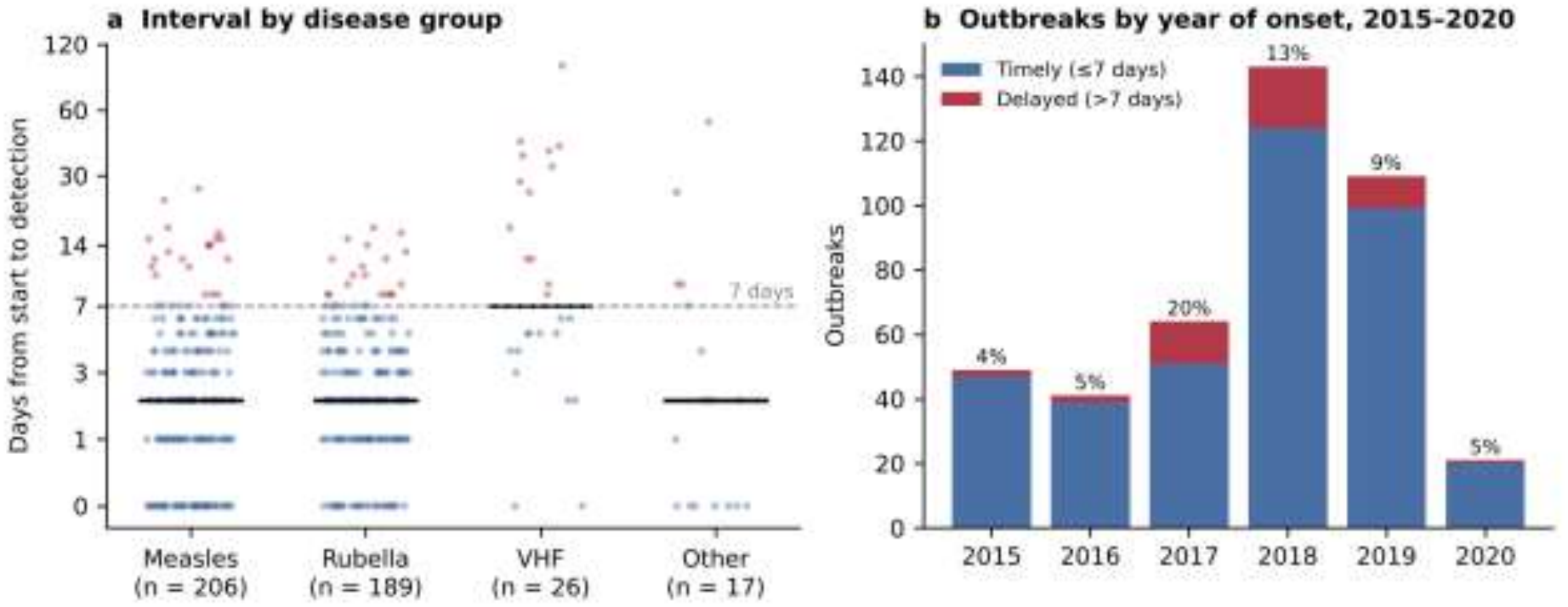
Interval from outbreak start to detection, Uganda 2000–2020. **a** Interval by disease group; each point is one outbreak, red points were detected after more than 7 days, horizontal bars show medians and the dashed line marks the 7-day target (logarithmic scale). b Timely and delayed outbreaks by year of onset, 2015–2020, with the percentage delayed above each bar. Abbreviations: VHF, viral haemorrhagic fever

**Table 1.** Characteristics of outbreaks by timeliness of detection, Uganda 2000–2020 (n = 438)

| **Characteristic** | **Timely (≤7 days), n = 383** | **Delayed (>7 days), n = 55** | **Total, n (% delayed)** | **p value** |
|---|---|---|---|---|
| **Disease group** |  |  |  | <0.001 |
| Measles | 186 (48.6) | 20 (36.4) | 206 (9.7) |  |
| Rubella | 171 (44.6) | 18 (32.7) | 189 (9.5) |  |
| VHF | 13 (3.4) | 13 (23.6) | 26 (50.0) |  |
| Other | 13 (3.4) | 4 (7.3) | 17 (23.5) |  |
| **Region** |  |  |  | 0.105 |
| Central | 89 (23.2) | 17 (30.9) | 106 (16.0) |  |
| Eastern | 75 (19.6) | 9 (16.4) | 84 (10.7) |  |
| Northern | 100 (26.1) | 7 (12.7) | 107 (6.5) |  |
| Western | 119 (31.1) | 22 (40.0) | 141 (15.6) |  |
| **Year of onset** |  |  |  | <0.001 |
| 2000–2014 | 3 (0.8) | 8 (14.5) | 11 (72.7) |  |
| 2015–2016 | 86 (22.5) | 4 (7.3) | 90 (4.4) |  |
| 2017–2018 | 175 (45.7) | 32 (58.2) | 207 (15.5) |  |
| 2019–2020 | 119 (31.1) | 11 (20.0) | 130 (8.5) |  |
| District outbreaks in previous 12 months, median (IQR) | 1 (0–1) | 0 (0–1) | 1 (0–1) | 0.377 |
| Start to detection, days, median (IQR) | 2 (1–4) | 12 (9–17) | 2 (1–5) | <0.001 |

Abbreviations: IQR, interquartile range; VHF, viral haemorrhagic fever. Notes: 1) Timely and delayed columns show n (column %), and the total column shows n (row % delayed), unless the median and IQR are specified; 2) p values from the chi-squared test, a Monte Carlo permutation test (5,000 permutations) where expected counts were below 5, or the Mann–Whitney U test; 3) VHF comprises Ebola, Marburg, Crimean–Congo haemorrhagic fever, Rift Valley fever and yellow fever; 4) Other comprises cholera (n = 8, 2 delayed), anthrax (n = 5, 1 delayed), and dengue fever, leptospirosis, meningitis and O’nyong-nyong fever (n = 1 each; the O’nyong-nyong fever outbreak was delayed).

### Model performance

Cross-validated discrimination was modest for all models (Table 2, Fig 3). The median AUROC was 0.55 for the disease-group-only model, 0.58 for penalised logistic regression, 0.63 for the random forest and 0.65 for XGBoost. Compared with penalised logistic regression, the AUROC was higher in every repeat for the random forest (median difference 0.056; range across repeats 0.019 to 0.108) and for XGBoost (0.067; 0.009 to 0.105). AUPRC values (0.22– 0.28) were about twice the outcome prevalence of 0.13, and the random forest had the highest AUPRC (0.28) but its advantage over penalised logistic regression was not consistent across repeats (difference 0.026; −0.013 to 0.075).

**Fig 3.**
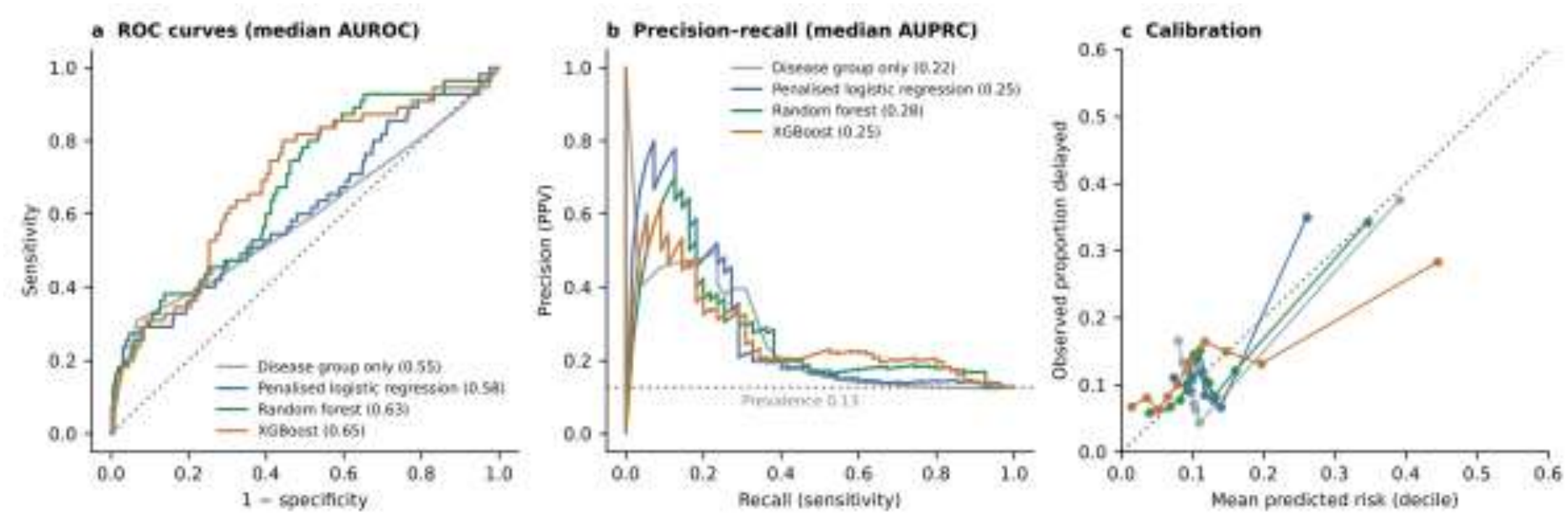
Discrimination and calibration of the prediction models, Uganda 2000–2020. **a** Receiver operating characteristic curves and b precision–recall curves from the out-of-fold predictions of one cross-validation repeat, with the median area across 20 repeats in brackets. c Calibration plot of observed against predicted risk by decile of predicted risk, pooling the out-of-fold predictions of all repeats. Dotted lines show chance (a), the outcome prevalence (b) and perfect calibration (c)

**Table 2.** Performance of the prediction models for delayed outbreak detection, Uganda 2000–2020.

| **Model** | **AUROC** | **AUPRC** | **Brier score** | **Calibration slope** | **Sensitivity, top 20%** | **PPV, top 20%** |
|---|---|---|---|---|---|---|
| **Internal validation (20 × 5-fold cross-validation; n = 438, prevalence 0.13)** |  |  |  |  |  |  |
| Disease group only | 0.55 (0.49–0.58) | 0.22 (0.19–0.24) | 0.103 (0.101–0.106) | 0.85 (0.69–0.94) | 0.36 (0.32–0.42) | 0.18 (0.15–0.23) |
| Penalised logistic regression | 0.58 (0.54–0.61) | 0.25 (0.21–0.29) | 0.105 (0.103–0.107) | 1.27 (0.80–1.72) | 0.34 (0.28–0.37) | 0.21 (0.18–0.23) |
| Random forest | 0.63 (0.59–0.68) | 0.28 (0.23–0.32) | 0.102 (0.100–0.106) | 0.88 (0.60–1.07) | 0.38 (0.31–0.42) | 0.24 (0.19–0.26) |
| XGBoost | 0.65 (0.60–0.69) | 0.25 (0.19–0.27) | 0.109 (0.104–0.116) | 0.50 (0.34–0.67) | 0.33 (0.27–0.37) | 0.20 (0.17–0.23) |
| **Temporal validation (test 2019–2020; n = 130, prevalence 0.08)** |  |  |  |  |  |  |
| Disease group only | 0.47 (0.33–0.65) | 0.09 (0.04–0.22) | 0.084 | -0.04 | 0.27 | 0.07 |
| Penalised logistic regression | 0.53 (0.35–0.71) | 0.12 (0.05–0.32) | 0.079 | 0.16 | 0.18 | 0.08 |
| Random forest | 0.42 (0.26–0.61) | 0.08 (0.04–0.19) | 0.086 | -0.44 | 0.18 | 0.08 |
| XGBoost | 0.41 (0.23–0.60) | 0.08 (0.04–0.21) | 0.110 | -0.22 | 0.09 | 0.04 |

Abbreviations: AUPRC, area under the precision–recall curve; AUROC, area under the receiver operating characteristic curve; PPV, positive predictive value. Notes: 1) Internal validation shows the median (2.5th–97.5th percentile) across 20 repeats; temporal validation shows the estimate with a 95% bootstrap confidence interval for AUROC and AUPRC; 2) temporal validation calibration slopes and top-20% metrics are point estimates based on only 11 delayed outbreaks and are unstable; slopes near zero or negative indicate that predicted risks were unrelated or inversely related to observed outcomes; 3) a Brier score of 0.110 in the development data corresponds to predicting the overall prevalence for every outbreak; 4) for the disease-group-only model, tied predictions meant that a median of 120 rather than 88 outbreaks were flagged.

Brier scores (0.102–0.109) were close to the value of 0.110 obtained by predicting the overall prevalence for every outbreak. Calibration-in-the-large was good for all models (intercepts close to 0), but the calibration slope showed that XGBoost predictions were too extreme (0.50), whereas those of the heavily penalised logistic regression were too conservative (1.27); the random forest was closest to ideal (0.88). When the 20% of outbreaks with the highest predicted risk were flagged, the random forest identified 38% of delayed outbreaks, with a PPV of 24%, meaning about four outbreaks would be flagged for each delayed one detected.

In temporal validation, the models were trained on 308 outbreaks up to 2018 (44 delayed) and tested on 130 outbreaks in 2019–2020 (11 delayed, 8.5%). No model discriminated better than chance: the AUROC was 0.47 for disease group alone, 0.53 (95% CI 0.35–0.71) for penalised logistic regression, 0.42 (0.26–0.61) for the random forest and 0.41 (0.23–0.60) for XGBoost (Table 2). All models over-predicted risk in the test period (mean predicted risk 0.13 for the random forest versus an observed proportion of 0.08), calibration slopes ranged from −0.44 to 0.16, and the random forest’s top 20% of predicted risks contained 2 of the 11 delayed outbreaks. With so few events, these estimates are imprecise, but none suggests useful performance. The case mix also differed between periods: measles made up 65.4% of test outbreaks compared with 39.3% of development outbreaks, rubella 30.0% compared with 48.7%, and VHFs 2.3% (3 outbreaks, none delayed) compared with 7.5%; the Northern region accounted for 35.4% of test outbreaks compared with 19.8% of development outbreaks.

### Explanations of predicted detection delay

The random forest, which had the highest cross-validated AUPRC, was explained with SHAP (Figs 4 and 5). Disease group had the largest global importance (mean absolute SHAP value 0.030), followed by year of onset (0.024), region (0.018), month of onset (0.013) and district outbreak history (0.007). A VHF diagnosis raised the predicted risk by a mean of 0.24 on the probability scale, from a baseline of 0.13, whereas measles and rubella lowered it slightly (−0.015 and −0.017). The year effect was concentrated in the outbreaks before 2015, which received SHAP values of about +0.14 to +0.30, while years from 2015 onwards contributed between −0.05 and +0.02 (Fig 5b). Outbreaks in the Northern region had lower predicted risk. A positive contribution of December onset reflected 10 outbreaks, 4 of them delayed (2 measles outbreaks in 2017, 1 rubella outbreak in 2018 and 1 O’nyong-nyong fever outbreak in 2019). None of these was a VHF or occurred before 2015, so this pattern is unrelated to the year effect and is likely to be a small-number effect (Fig 5c).

**Fig 4.**
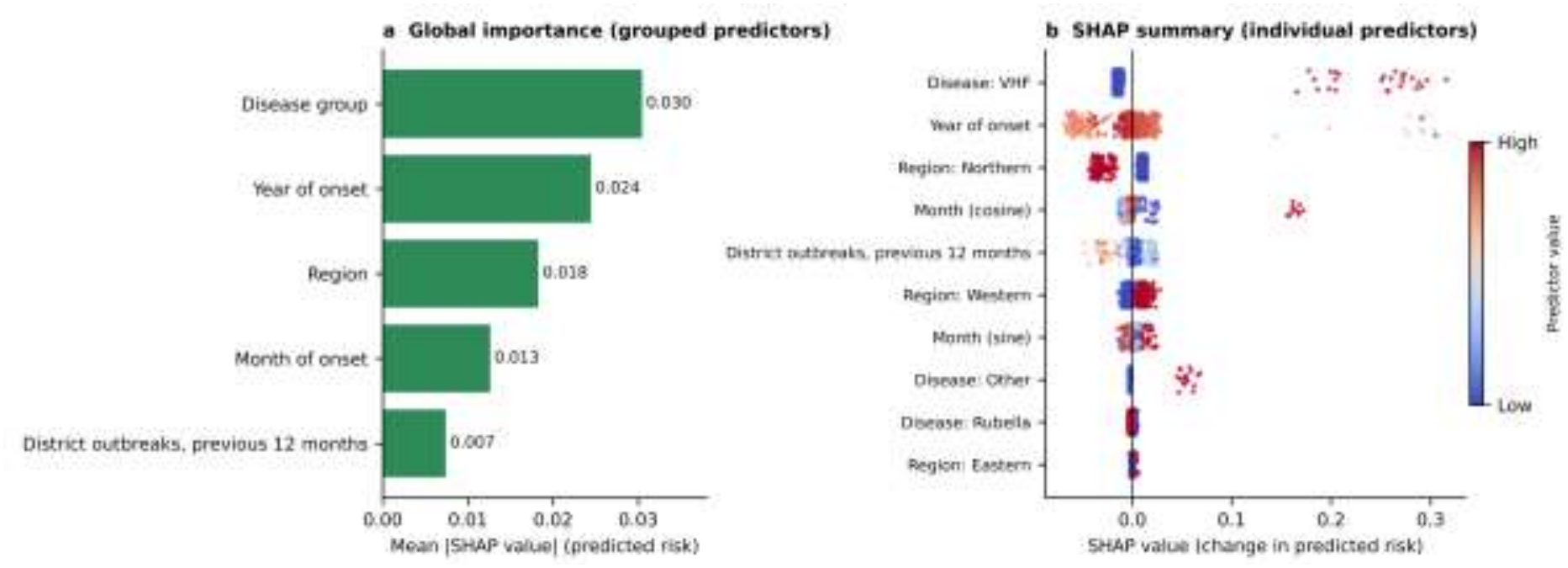
SHAP-based interpretation of the random forest model, Uganda 2000–2020. **a** Mean absolute SHAP value for each predictor, with dummy and trigonometric terms summed. b SHAP values of individual predictor terms for each outbreak, coloured by predictor value. Abbreviations: SHAP, SHapley Additive exPlanations; VHF, viral haemorrhagic fever. Note: SHAP values are on the probability scale; reference categories are measles (disease group) and the Central region

**Fig 5.**
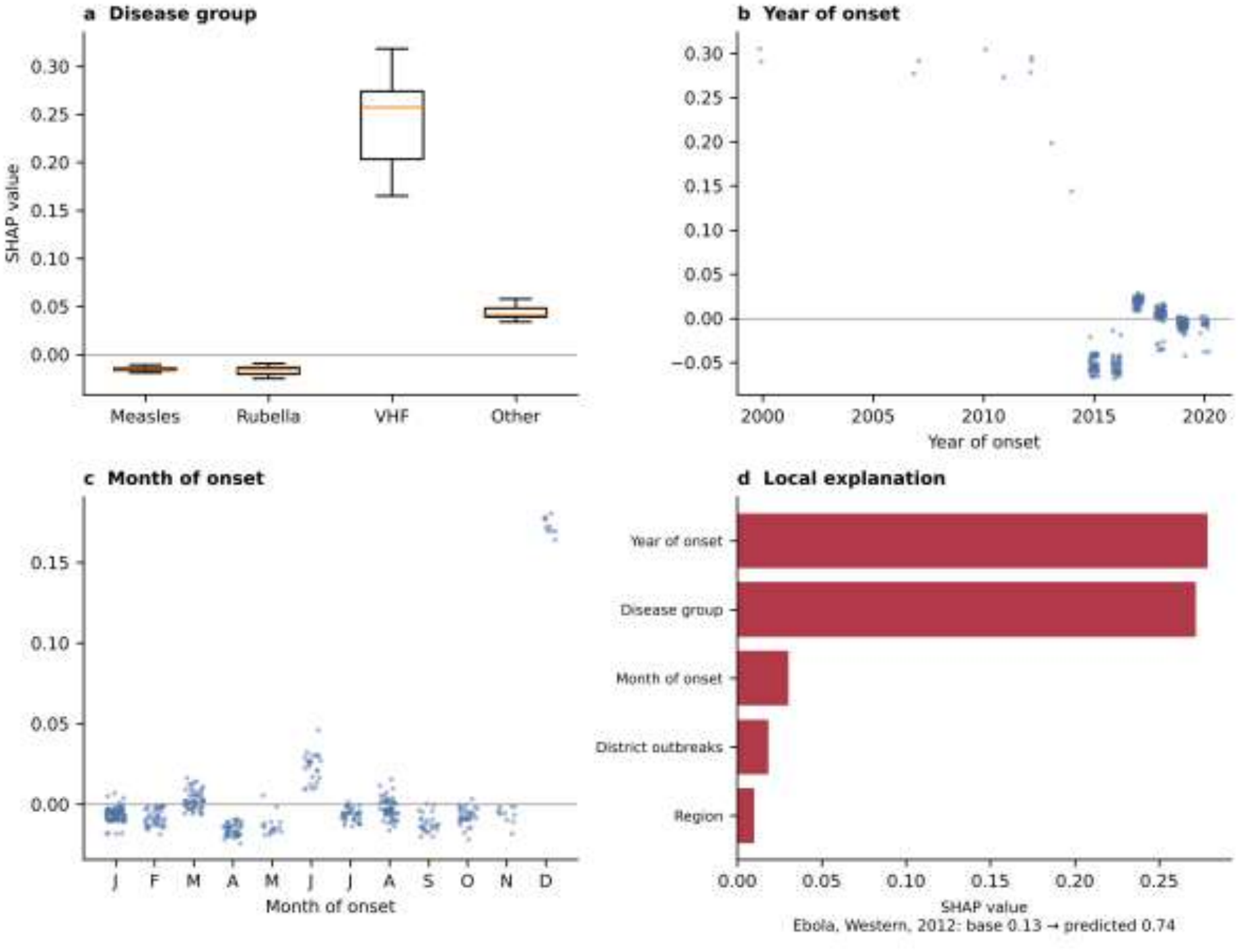
SHAP dependence plots and local explanation, Uganda 2000–2020. **a** SHAP values for disease group by disease. b SHAP values for year of onset. c SHAP values for month of onset. d Contributions of each predictor to the prediction for the delayed outbreak with the highest predicted risk. Abbreviations: SHAP, SHapley Additive exPlanations; VHF, viral haemorrhagic fever

The local explanation for the delayed outbreak with the highest predicted risk, a 2012 Ebola outbreak in Kibaale District detected after 28 days, showed that its predicted risk of 0.74 was driven almost equally by its year of onset (+0.28) and disease group (+0.27) (Fig 5d). Importance rankings were moderately stable across refitted models (median Spearman correlation 0.70, IQR 0.60–0.90), and disease group ranked first in 18 of 20 models. The penalised logistic regression agreed on the direction of the main effects, with the largest standardised coefficients for VHF (+0.22), year of onset (−0.10) and the Northern region (−0.09).

### Sensitivity analyses

Results were similar after excluding outbreaks with an interval of 0 days (AUROC 0.59 for penalised logistic regression and 0.63 for the random forest; Table 3). When the analysis was restricted to outbreaks from 2015–2020, which removed the early VHF records, discrimination fell to 0.54 and 0.60, and AUPRC was barely above the prevalence. Using a 14-day threshold, discrimination was higher (0.73 and 0.79) but was based on only 21 events, 9 of them VHFs. Modelled as a continuous outcome, the predictors explained little of the variation in the logarithm of the interval (cross-validated R² 0.06 for ridge regression and 0.08 for XGBoost).

**Table 3.** Sensitivity analyses of cross-validated discrimination, Uganda 2000–2020.

| **Analysis** | **Outbreaks / events (prevalence)** | **AUROC, PLR** | **AUROC, RF** | **AUPRC, PLR** | **AUPRC, RF** |
|---|---|---|---|---|---|
| Main analysis | 438 / 55 (0.13) | 0.58 | 0.63 | 0.25 | 0.28 |
| Excluding 0-day intervals | 353 / 55 (0.16) | 0.59 | 0.63 | 0.30 | 0.31 |
| Outbreaks starting 2015–2020 only | 427 / 47 (0.11) | 0.54 | 0.60 | 0.13 | 0.14 |
| Delayed detection defined as >14 days | 438 / 21 (0.05) | 0.73 | 0.79 | 0.31 | 0.33 |

Abbreviations: AUPRC, area under the precision–recall curve; AUROC, area under the receiver operating characteristic curve; PLR, penalised logistic regression; RF, random forest. Notes: 1) Main analysis from 20 repeats and sensitivity analyses from 5 repeats of 5-fold cross-validation (medians); 2) with the interval modelled as a continuous outcome (log days), the median cross-validated R<sup>2</sup> was 0.06 for ridge regression and 0.08 for an XGBoost regressor, with median absolute errors of 3.2 and 3.3 days.

## Discussion

In this analysis of 438 infectious disease outbreaks recorded in Uganda’s national compendium, about one in eight was detected more than 7 days after it began. The type of disease was the clearest marker of risk: half of VHF outbreaks missed the 7-day target, compared with fewer than one in ten measles or rubella outbreaks. Beyond this, the characteristics that are known when an outbreak begins carried little predictive information. Machine learning models discriminated modestly better than penalised logistic regression within the data, but no model predicted delayed detection in 2019–2020 better than chance, and explanation of the models showed that much of their apparent skill came from a group of early VHF records rather than from generalisable patterns.

The slower detection of VHFs agrees with the findings of Fieldhouse and colleagues, who reported a longer median start-to-detection interval for VHF outbreaks than for others in 2018– 2022 [7], and with the early action review of the 2026 Bundibugyo virus disease outbreak, which identified low clinical suspicion as a bottleneck to detection [19]. VHFs are rare and present with non-specific early symptoms, so they may not be suspected at the first contact with the health system, whereas measles and rubella are detected through established case-based surveillance with laboratory confirmation. The overall proportion of outbreaks meeting the detection target in our study (87%) was higher than the 54% reported across five countries [4]. This difference probably reflects the case mix of the compendium, which is dominated by measles and rubella, and the definition of the start date, which may default to the first health-system contact when symptom onset is unknown; one in five outbreaks in our data had an interval of 0 days.

The explainability analysis was most useful as an audit of the models. SHAP showed that year of onset was the second most important predictor, but that its contribution came almost entirely from the 11 outbreaks before 2015. All of these were VHFs compiled retrospectively from published reports, and 8 were detected late, so year of onset largely encoded how and when an outbreak was documented rather than a change in surveillance performance that could be expected to continue. This explains why discrimination fell when the analysis was restricted to 2015–2020 and why the models failed in temporal validation. Without the explanations, the cross-validated AUROC of 0.63–0.65 could have been read as evidence of a usable early-warning tool. This illustrates a broader point: explainability methods are valuable not only for communicating predictions to decision-makers, but also for detecting when a model has learnt artefacts of data collection [17]. The same lesson applies to predictive modelling for outbreak detection more generally. Historical outbreak records are shaped by how and when events were documented, and models trained on them can appear accurate in cross-validation while learning those artefacts. Before artificial intelligence tools for outbreak prediction are used to guide public health decisions, they should be validated on later time periods and their explanations audited against epidemiological knowledge.

The modest and inconsistent gain from machine learning is consistent with evidence that flexible algorithms rarely outperform well-specified regression when the number of outcome events is small and the predictors are few and coarse [11]. With 55 events, our sample was below the size needed to develop a stable model with 10 parameters [14], and calibration slopes showed both overfitting (XGBoost) and over-shrinkage (penalised logistic regression). A simple rule that treats every suspected VHF as at high risk of delayed detection captures the clearest and most robust part of the signal, and is consistent with existing priorities for VHF surveillance.

The implication for practice is that predicting which outbreaks will be detected late, from information known at onset, is not yet feasible with the compendium alone. The reasons for delayed detection are more likely to lie in surveillance processes that the compendium does not record, such as weekly reporting completeness, clinician awareness, distance to health facilities, health-seeking behaviour, laboratory access and specimen transport times. Uganda’s weekly surveillance data on DHIS2 record reporting completeness and timeliness at district level, and linking these with the compendium would allow future models to test such process indicators directly. Because longer detection times are associated with larger and deadlier outbreaks in Uganda [8], continued routine measurement of detection timeliness against the 7-1-7 target [2] remains essential, regardless of whether it can be predicted.

### Strengths and limitations

This study used the largest Ugandan dataset on outbreak detection timeliness analysed to date, compared machine learning with appropriate regression and simple benchmarks, used repeated cross-validation with nested tuning and a temporal validation, assessed calibration as well as discrimination, and examined the stability of explanations. The data are publicly available and the analysis code is shared, so the results can be reproduced.

The study also has important limitations. First, the number of delayed outbreaks was small relative to the number of predictors, and the sample was smaller than recommended for model development, so all performance estimates are uncertain. Second, the cohort was dominated by measles and rubella, and other disease groups were represented by few outbreaks. Third, start and detection dates were recorded retrospectively for many events, and the definition of the start date may have shortened some intervals; excluding 0-day intervals did not change the conclusions. Fourth, the pre-2015 records were compiled from published reports and are likely to over-represent large, well-documented VHF outbreaks. Fifth, the dataset ends in 2020, does not include notification dates, and excludes COVID-19 and malaria, so the notification and response targets and more recent surveillance performance could not be assessed. The compendium contains no information on the sociodemographic characteristics of affected populations, so differences in detection timeliness between population groups, such as refugee or remote communities, could not be assessed. Finally, the predictors were limited to what the compendium records, and the models were not externally validated in other settings.

## Conclusions

Viral haemorrhagic fever outbreaks in Uganda were frequently detected after the 7-day target, but other characteristics known when an outbreak begins provided little information about which outbreaks would be detected late. Explainable machine learning added modest discrimination over regression within the data, did not generalise to later years, and revealed that its apparent skill depended on early, retrospectively documented records. Improving the prediction of detection delay will require linking outbreak records with data on surveillance processes rather than applying more complex algorithms to the same limited information.

## Data Availability

No new data were generated by this study. The dataset analysed during the current study (Outbreak Timeliness Metrics Dataset.xlsx) is publicly available in the Figshare repository via [https://doi.org/10.6084/m9.figshare.21792668.v1](https://doi.org/10.6084/m9.figshare.21792668.v1). The analysis code is publicly available on GitHub ([https://github.com/petrellicharz45/outbreak-timeliness-ml-uganda](https://github.com/petrellicharz45/outbreak-timeliness-ml-uganda)) and archived on Zenodo, version 1.0.0 ([https://doi.org/10.5281/zenodo.25481295])

## Acknowledgments

The author thanks the Uganda National Institute of Public Health and the authors of the public health emergency compendium for making the data publicly available.

## Supporting information

**S1 Checklist. Completed TRIPOD+AI checklist.** Page and line numbers where each reporting item is addressed.

**S1 File. Supplementary results.** Hyperparameter search grids and selected values, penalised logistic regression coefficients, SHAP importance, cross-validation results for every repeat, temporal validation and sensitivity analyses (.xlsx).

